# Burden of enteric and non-enteric adenovirus-associated pediatric diarrhea in low- and middle-income countries

**DOI:** 10.64898/2026.12.21.26371102

**Authors:** James A. Platts-Mills, Forida Nazib, Matthew Kinahan, Korin Eckstrom, Ramiro Barrantes-Reynolds, Sharon Tennant, Karen Kotloff, Benjamin Lee

**Affiliations:** Department of Medicine, Division of Infectious Diseases & International Health, University of Virginia School of Medicine; Charlottesville, VA; Department of Microbiology and Molecular Genetics, University of Vermont Larner College of Medicine; Burlington, VT; Department of Medicine, University of Maryland School of Medicine; Baltimore, MD; Department of Pediatrics, University of Maryland School of Medicine; Baltimore, MD; Department of Pediatrics, University of Vermont Larner College of Medicine; Burlington, VT

## Abstract

Species F enteric adenovirus types 40 and 41 have long been recognized as important etiologic agents of severe childhood diarrhea, but the role of the myriad non-enteric adenovirus types in pediatric diarrhea burden remains unclear. To address this, we employed an amplicon-based sequencing approach to identify all infecting adenovirus types detected in the stool of diarrheal cases and matched healthy controls in the Global Enteric Multisite Study (GEMS), the largest case-control study of childhood diarrheal etiology ever conducted in low- and middle-income countries (LMICs). We did not identify non-enteric adenoviruses as a significant cause of pediatric diarrhea among children in LMICs. We observed a remarkably high diversity of adenovirus types in both cases and controls. However, we re-confirmed significant associations between types 40 and 41 with moderate-to-severe diarrhea, suggesting that future efforts targeting adenovirus-associated diarrhea surveillance and vaccine development should focus exclusively on types 40 and 41.

## INTRODUCTION

Due to declines in rotavirus-associated diarrhea burden following global introduction of live-attenuated oral rotavirus vaccines, other diarrheal pathogens have risen in prominence as etiologies of pediatric gastroenteritis in low- and middle-income countries (LMICs). Unlike in high-income countries, where noroviruses have now become firmly established as the leading cause,^1^ infections with species F human adenovirus (HAdv) types 40 and 41 (F40/F41), also referred to as enteric adenoviruses, are now a major cause of diarrhea in many LMICs.^2,3^ This revelation has been aided over the past decade by the widespread application of sensitive, quantitative PCR (qPCR)-based molecular diagnostics, which has uncovered a previously under-estimated burden of disease compared to studies that used serotype-specific stool ELISA for detection.^4–6^

Human adenoviruses are icosahedral, non-enveloped, double-stranded DNA viruses belonging to the family Adenoviridae, genus Mastadenovirus. Over one hundred different virus types, identified numerically, are grouped across seven different species, labeled as A-G (**Table 1**). Some have well-characterized tropisms for specific tissue types and cause characteristic human diseases, such as acute respiratory infections (types 4 and 7) and epidemic keratoconjunctivitis (multiple types within species D), but a wide diversity of virus types can cause any number of clinical manifestations.^7^ Enteric adenovirus types HAdv-F40 and F41 are unique as the only adenoviruses exclusively associated with acute gastroenteritis, which can often be quite severe due to dehydration caused by fever, vomiting, and diarrhea.^8–11^ However, a large number of non-enteric adenovirus types can readily be detected in stool specimens. Due to their diversity, the role of specific non-enteric adenovirus types as etiologic agents of pediatric gastroenteritis remains unclear. Stool shedding of adenoviruses may be observed in many contexts, including prolonged shedding after remote primary infection, re-activation of latent viruses in the setting of other concurrent illnesses, or as incidental detection in the setting of acute adenovirus-associated respiratory infections.^12^ Prior studies investigating the role of non-enteric adenoviruses as causative agents of gastroenteritis have been limited by sample size and power.

**Table 1.** Adenovirus species and types.

| **Species** | **Type** |
|---|---|
| A | 12, 18, 31, 61 |
| B | 3,7,11,14,16,21,34,35,50,55,66,68,76,77,78,79,106,114 |
| C | 1,2,5,6,57,89,104,108 |
| D | 8,9,10,13,15,17,19,20,22,23,24,25,26,27,28,29,30,32,33,36,37,38,39,42,43,44,45,46,47,48,49,51,53,54,56,58,59,60,62,63,64,65,67,69,70,71,72,73,74,75,80,81,82,83,84,85,86,87,88,91,92,93,94,95,96,97,98,99,100,101,102,103,105,107,109,110,111,112,113 |
| E | 4 |
| F<sup>*</sup> | 40, 41 |
| G | 52 |

\*Species F types 40 and 41 are considered enteric types, with all other species considered non-enteric

Therefore, we leveraged the large data and specimen repository of The Global Enteric Multicenter Study (GEMS) to interrogate the role of non-enteric adenoviruses as causative agents of acute gastroenteritis among children in LMICs. GEMS was a case-control study conducted during 36 months at each site from December 2007 to March 2011 to determine the incidence, etiology, and adverse clinical consequences of moderate-to-severe acute diarrhea (MSD) in children <5 years of age in seven LMICs: Bangladesh, India, Pakistan, The Gambia, Kenya, Mali, and Mozambique.^5^ Prior analysis using molecular diagnostics revealed a very high burden of enteric adenovirus infections: the overall attributable fraction of diarrhea in GEMS for HAdv-F40/F41 was ∼7.6%;^2^ in the follow-up study Vaccine Impact on Diarrhea in Africa (VIDA), conducted in 2015-2018 in the three Africa sites using the same molecular diagnostic approach in GEMS, the attributable fraction was 2.7%.^11^ However, type-specific diarrheal attribution for all other (i.e. non-enteric) types has not yet been performed.^2^

## METHODS

### Study design

We performed a post-hoc case-control analysis of the species- and type-specific burden of adenovirus infections in GEMS. Eligibility criteria, participant selection, and data collection have previously been described, including collection of clinical information (e.g. gastrointestinal and respiratory symptoms) and sociodemographic and epidemiological variables.^5^ In brief, for each case of MSD, 1-3 healthy matched community control children were enrolled and a single stool sample or rectal swab was collected. A sub-set of children, representing 300 randomly selected cases from each age strata assessed (0-11 months, 12-23 months, and 24-59 months), matched 1:1 with the first available matched control at each site, were selected for comprehensive molecular diagnostic testing.^2^ Stool samples underwent total nucleic acid (TNA) extraction via a modified protocol using the QIAamp Fast DNA Stool mini kit (QIAGEN, Hilden, Germany), and real-time qPCR was performed using custom Taqman Array Cards (TAC, ThermoFisher Scientific, Carlsbad, CA) that included primer-probe sets targeting the HAdv-F40/F41 fiber gene^13^ and a pan-adenovirus hexon gene target,^14,15^ as previously described.^2^

All GEMS cases and controls positive for the pan-adenovirus target at cycle threshold (Ct) <30, irrespective of HAdv-F40/F41 results, and with stored TNA were selected for adenovirus type identification by amplicon sequencing. This threshold was chosen to exclude specimens both of less clear clinical significance and unlikely to contain virus at quantities sufficient for sequencing.

Because this was a secondary analysis of previously collected and fully de-identified data and specimens, this project was considered to not be human subjects research. Data from the parent GEMS study were already available by request at ClinEpiDB (https://clinepidb.org/ce/app). Data acquisition for this project was initiated February 19, 2021, and specimen acquisition from the GEMS repository for this project was initiated August 22, 2022.

### PCR amplification

TNA specimens underwent conventional end-point PCR amplification using Ad1 (forward: 5’-CTGATGTACTACAACAGCACTGGCAACATGGG-3’) and Ad2 (reverse: 5’-GCGTTGCGGTGGTGGTTAAATGGGTTTACGTTGTCCAT-3’) primers targeting the hexon hypervariable 7 gene region, which can detect most adenovirus types yielding an amplicon of 605-632 base pairs (bp).^16^ PCR reactions were performed in 96-well plates using the QIAGEN OneStep RT-PCR kit (QIAGEN). Each reaction consisted of 5 ul RT-PCR buffer (1X), 1 ul of 10 mM dNTP mix, 1 uL RT-PCR enzyme mix, 600 nM each of Ad1 and Ad2 primers, 5 uL template, and nuclease-free water (NFW) added for a final reaction volume of 25 uL. PCR was performed on the SimpliAmp thermal cycler (Applied Biosystems, Waltham, MA). Cycling parameters omitted the reverse transcription step and consisted of initial denaturation at 95°C for 15 minutes followed by 40 cycles of denaturation at 94°C for 30 seconds, annealing at 50°C for 30 seconds, and extension at 72°C for 60 seconds, with final extension at 72°C for 10 minutes. Each plate included a no-template negative control (NTC) consisting of nuclease-free water (NFW) and a positive control consisting of the hexon gene from HAdv-F41 (GenBank accession X51783.1), ordered as a gBlock Gene Fragment (Integrated DNA Technologies, Coralville, IA) and diluted in NFW, or a previously sequenced-confirmed PCR product.

For specimens that failed to yield a type assignment following subsequent sequence analysis (as described below), PCR amplification of the original TNA extract was attempted at least once using an alternate primer pair, contingent on sufficient sample volume. For this, primers AdhexF2 (forward: 5’-GGYCCYAGYTTYAARCCCTAYTC-3’) and AdhexR2 (reverse: 5’-GGTTCTGTCICCCAGAGARTCIAGCA-3’), which target hexon hypervariable regions 1-6 generating amplicons ranging from 688-821 bp, were used.^17^ Amplification was performed as described above for Ad1/Ad2. Each plate contained NTC and a positive control consisting of a previously sequenced-confirmed PCR product.

All PCR products, including positive and negative controls, were carried through from initial amplification through all subsequent steps until completion of type assignments.

### Amplicon purification and quantification

Amplicons were purified using AMPure XP magnetic beads (Beckman Coulter, Brea, CA) according to manufacturer’s instructions with minor modifications. Purified DNA was quantitated using a modified Sybr Gold-based quantification protocol^18^ in 96-well plate format. Detailed methods for purification and quantification are provided in the Supplementary Materials.

#### Long-read Oxford Nanopore Technologies sequencing

Long-read amplicon sequencing was performed using the Oxford Nanopore Technologies platform (ONT, Oxford, United Kingdom). Library preparation was performed in up to 96-plex using the Native Barcoding Kit 96 V14 (SQK-NBD114.96) according to manufacturer’s instructions without any modifications, utilizing the protocol current at the time (NBA_9170_v114_revK_15Sep2022). For each specimen, 200 fmol of purified DNA was loaded for the initial end-prep step, estimated as 77 ng DNA using an average amplicon size of ∼620 bp; samples with DNA concentrations below this total were loaded with the maximum allowable input volume (11.5 uL). Due to the targeted amplicon sizes, only Short Fragment Buffer was used in the adaptor ligation and clean-up steps. The full manufacturer’s protocol worksheet is provided in the Supplementary Materials. Each library was sequenced to completion on the PromethION 2 sequencer at the Vermont Integrated Genomics Resource Core Facility, University of Vermont.

### Sequence analysis

For bioinformatic management of sequence data, a workflow was created using Nextflow,^19^ and a Singularity container^20^ was created to capture the computing environment required for the data pipeline. Data computation was performed in the Vermont Advanced Computing Core (VACC) using the R Programming Language^21^ and RStudio,^22^ using Git for source control. Quality control reports for each sequencing library run was generated using NanoComp.^23^ Barcodes were removed using Porechop.^24^ Trimming was performed using nanoq.^25^ Sequence reads were filtered to include only those 550-1000 bp in length, capturing the expected amplicon range for both primer sets used, and for average Phred quality score (Q-score) ≥ 10.

### Adenovirus type assignment

For final adenovirus type assignment, the reference library maintained by the Human Adenovirus Working Group^26^ was used for sequence alignment. This curated database contains the whole genome for every recognized canonical human adenovirus type. The version (Dec 17, 2023) that was current at the time of analysis contained 113 accessions, each for a single adenovirus type. The datafile was kindly provided by Don Seto, the committee chairman, and is provided in the Supplementary Materials. A summary of all adenovirus types included, grouped by species, is shown (**Table 1**). For final type assignments, BLAST analysis^27^ of post-filter sequence reads for each specimen was performed against the reference library. Detailed descriptions of the parameters applied to define type assignments, including co-infections, are provided in the Supplementary Materials.

### Validation of ONT results

Validation of ONT results was performed in several ways. First, the distribution of enteric versus non-enteric type results was visualized by comparing the distribution of typed specimens as a function of the GEMS pan-adenovirus and HAdv-F40/F41 Ct results, to ensure that samples expected to type as HAdv-F40/F41 (or not) separated accordingly. Virus quantity for all specimens in which HAdv-F40 or F41 was detected by ONT was estimated by scaling the pan-adenovirus Ct value from GEMS by the proportion of usable sequence reads aligning to HAdv-F40 or F41 and plotting against the GEMS HAdv-F40/F41 results. In addition, a small subset of specimens was selected to confirm type results by Sanger sequencing, using new PCR amplicons generated from the original TNA specimen and another subset of samples underwent repeat ONT sequencing; full details are included in the Supplementary Materials. Finally, because species G, type 52 (G52) was first identified after publication of the primer sets used here,^28^ to ensure the primers accurately identified G52, PCR using Ad1/Ad2 primers was performed using the G52 hexon gene (Genbank accession DQ923122), ordered as a gBlock (IDT) as template to ensure appropriate amplification.

### Specimen blinding

All personnel who performed the lab assays, bioinformatic analysis, and type assignments were blinded to case and control status until type assignments had been completed.

### Statistical analysis

Basic descriptive analyses were used to demonstrate species- and type-specific adenovirus frequencies. Categorial outcomes were compared using Chi-square or Fisher’s exact test with estimates of proportion difference and associated odds ratios (OR) and 95% confidence intervals (CIs). Statistical significance was set at two-sided P < 0.05. False discovery rate correction for multiple comparisons was performed using the Benjamini-Hochberg procedure.^29^ For all typed specimens, estimation (in arbitrary units) of virus quantity was performed by scaling the percentage of sequence reads assigned a specific adenovirus type to the original GEMS pan-adenovirus Ct value.

We estimated the association between adenovirus quantity and MSD using conditional logistic regression to account for the matched case-control design of the GEMS study. ^2^ Models were implemented using the coxme package in R, with a stratum defined for each matched case-control pair. These analyses were conducted separately for adenovirus species as well as for the individual adenovirus types that were identified in at least 10 samples. The primary exposure was the log10-transformed quantity of the adenovirus species or type. To account for geographic variation in pathogen-specific risk, we included a site-specific random slope for the adenovirus quantity.

For each MSD case *i*, we calculated an individual-level attributable fraction (*AFe_i_*) based on the predicted odds ratio (*OR_i_*) from the CLR model:

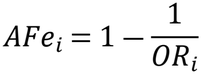

The predicted odds ratio represents the odds of MSD at the observed pathogen quantity, accounting for both fixed effects and site-specific random effects. Individual *AFe_i_* values were restricted to a range from 0 to 1, inclusive.

Population-level attributable fractions (*AF_pop_*) were calculated as the arithmetic mean of the individual *AFe_i_* values across all cases within a specific site or across the entire study population:

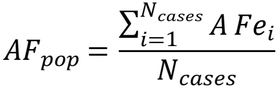

To estimate 95% CIs for the population-level AFs, we employed a parametric bootstrap. We first fit the CLR model to obtain the vector of fixed-effect coefficients and their associated variance-covariance matrix. We then drew 1,000 samples from a multivariate normal distribution defined by these parameters. For each simulated set of coefficients, we recalculated the individual *AFe_i_* and the resulting *AF_pop_* for each site. The 2.5th and 97.5th percentiles of the simulated distribution of *AF_pop_* were used to define the 95% CIs.

To explore the association between specific adenovirus species or types and respiratory symptoms among MSD cases, we fitted multivariable logistic regression models. These models evaluated the presence of maternal report of cough and difficulty breathing as a function of log10-transformed adenovirus species/type quantities, adjusting for child age in months and study site (as a fixed effect), and reported as odds ratios (ORs) with 95% confidence intervals. All statistical analyses were performed in RStudio, version 2024.04.1, using R version 4.4.1.^21,22^

## RESULTS

### Specimen selection and sequencing

From the GEMS TAC dataset, which contained 10,566 total children with valid adenovirus Ct results (5285 cases and 5281 controls), a total of 2285 specimens were identified with pan-adenovirus Ct <30, 1157 cases and 1128 controls (**Figure 1**). Of all identified specimens, 2226 had sufficient TNA volume in the specimen repository for typing, 1119 cases (96.7% of targeted specimens) and 1107 controls (98.1% of targeted specimens). Specimens with insufficient TNA for typing were excluded from all further analyses, yielding a final dataset of 10,507 evaluable children (including considered negative for adenovirus, defined here as pan-adenovirus Ct≥30): 5247 cases and 5260 controls. Of the 2226 specimens for which typing was attempted, 1889 (84.9%) specimens were successfully sequenced and assigned to at least one adenovirus type. The distribution of total and successfully typed specimens, by site, are shown (**Table 2**). The majority of successfully typed specimens (1540, 81.5%) had a single adenovirus type identified, while 310 (16.4%) were co-infections with two adenovirus types identified, and 39 (2.1%) contained three adenovirus types. The proportions of successfully typed specimens significantly varied by site (p<0.0001), with the India site having a lower frequency of successfully typed specimens.

**Figure 1.**
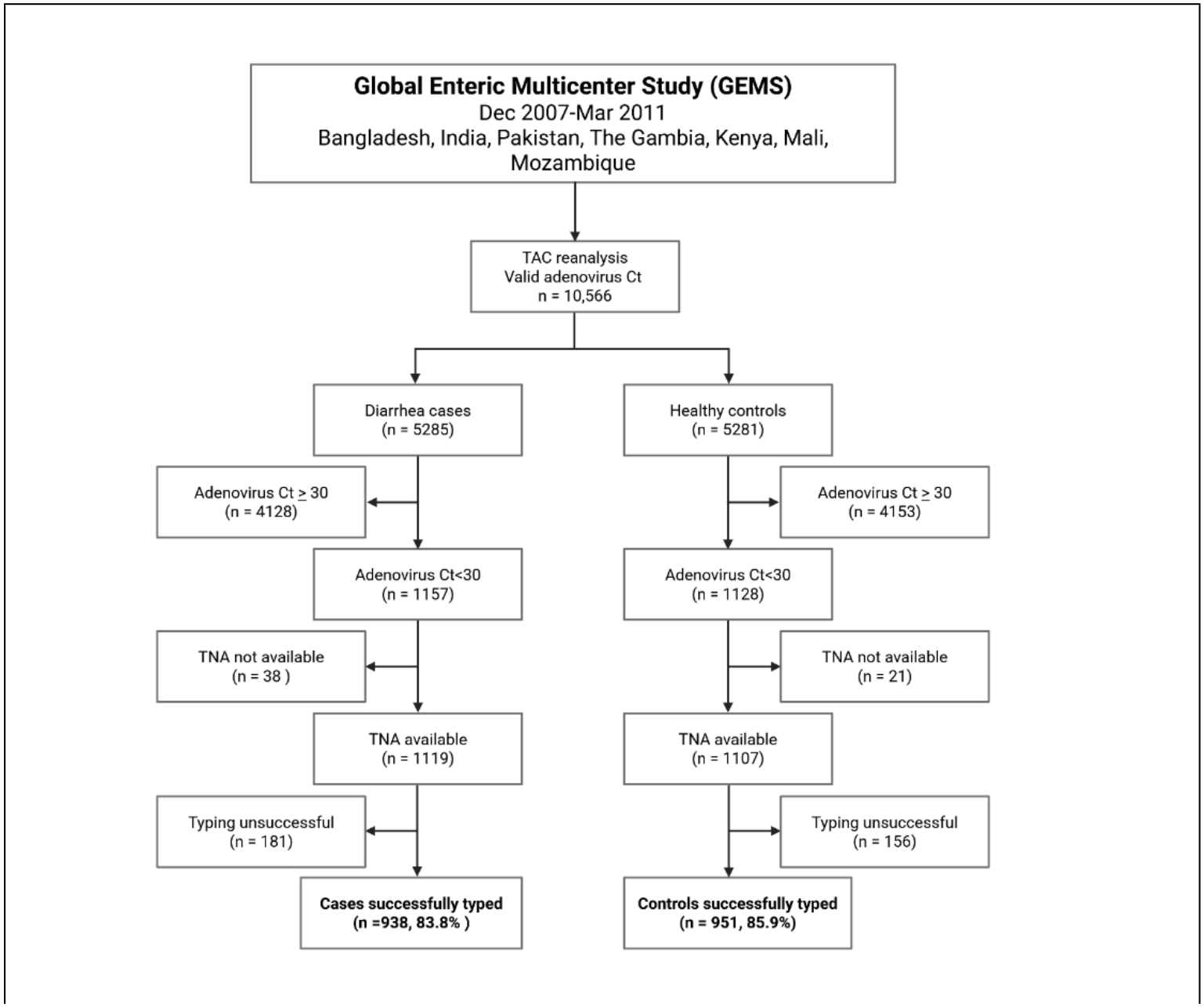
Specimen selection for adenovirus typing in GEMS. TNA: total nucleic acids.

**Table 2.** Summary of typed versus untypeable specimens by study site.

|  | **Evaluable specimens** | **Successfully typed<sup>1</sup>** |  | **Unable to be typed<sup>1</sup>** |  |
| **Site** | N | N | % | N | % |
|---|---|---|---|---|---|
| Bangladesh | 239 | 205 | 85.8 | 34 | 14.2 |
| India | 383 | 255 | 66.6 | 128 | 33.4 |
| Kenya | 282 | 261 | 92.6 | 21 | 7.4 |
| Mali | 370 | 335 | 90.5 | 35 | 9.5 |
| Mozambique | 205 | 176 | 85.9 | 29 | 14.1 |
| Pakistan | 384 | 351 | 91.4 | 33 | 8.6 |
| The Gambia | 363 | 306 | 84.3 | 57 | 15.7 |
| **Total** | 2226 | 1889 | 84.9 | 337 | 15.1 |

1. p<0.0001 by Chi-square test for proportion differences across sites

### Adenovirus species and type prevalence

A total of 2277 adenovirus infections, including co-infections, were detected across all 1889 specimens typed, representing 89 unique adenovirus types identified across species A-F. No species G infections were detected. The most prevalent species was D (30.1%), followed by C (25.1%), F (19.7%), A (14.8%), B (9.9%), and E (0.4%) (**Table 3**). The most prevalent types were F41 (10.7% of all infections), F40 (9.0%), C2 (7.8%), C1 (7.6%), A12 (4.8%), C108 (4.2%), A31 (3.6%), A18 (3.5%), A61 (2.9%), and B16 (2.6%) (**Figure 3**, **Table 3**). The full rank-order list of all types is provided in the Supplementary Materials. While species D was the most prevalent, the most frequently detected type within species D was D27, representing only 2.2% of all detected types. Therefore, the high prevalence of species D infections resulted from the combination of many species D types, but each at very low frequency. Among all identified types, 2160 (94.9%) total infections, representing 1803 (95.4%) successfully typed specimens, were identified using the Ad1/Ad2 primer set for amplicon generation, while 117 (5.1%) total infections, representing 86 (4.6%) specimens, were typed using the AdhexF2/AdhexR2 primer set. The same overall distribution in prevalence at both the species and type levels were observed when only the primary infecting type for each specimen was considered (Supplementary Materials).

**Figure 3.**
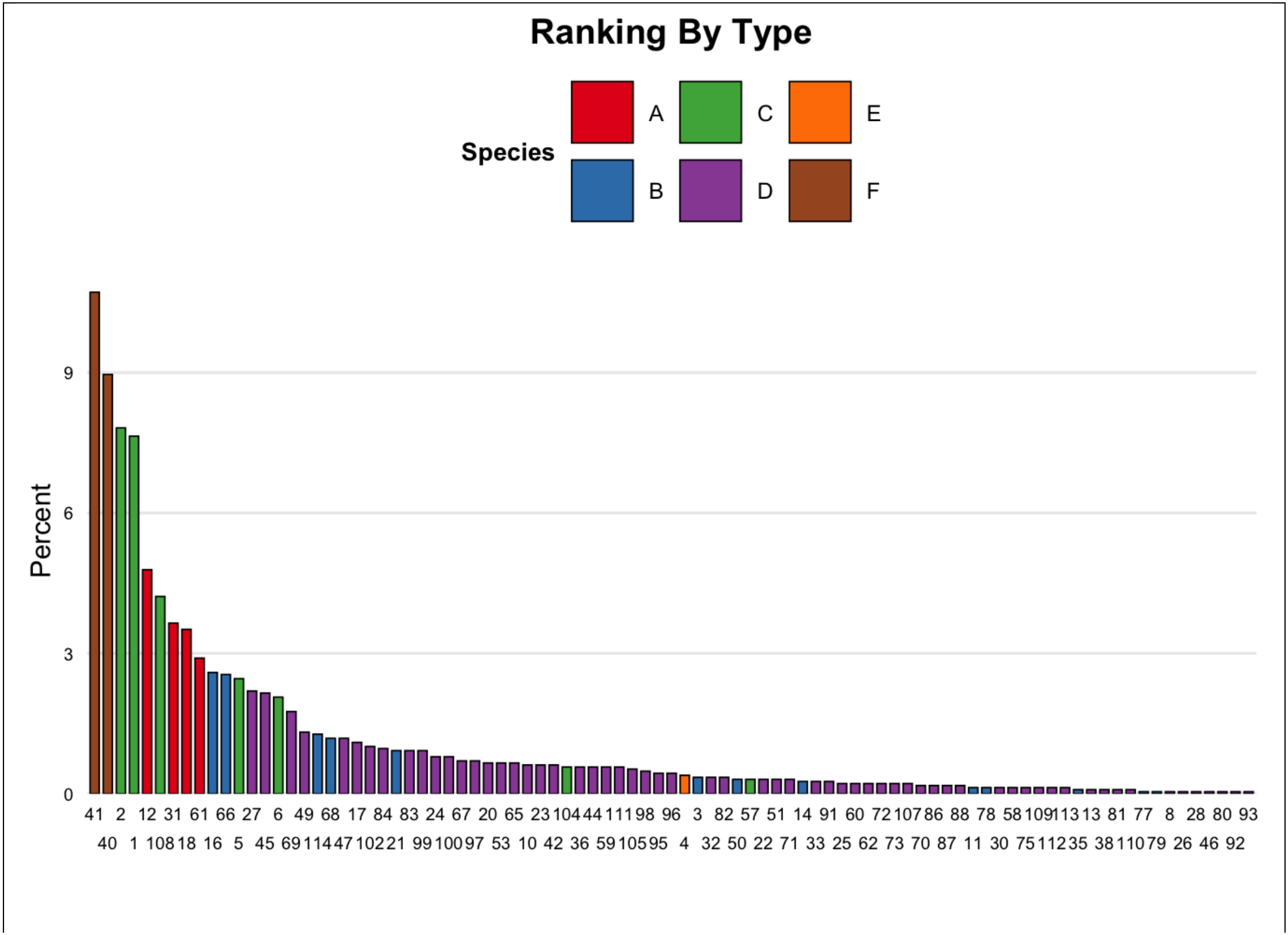
Prevalence of all adenovirus types in GEMS with pan-adenovirus Ct<30 and successful sequence confirmation, in ranked order.

**Table 3.** Summary of adenovirus species and the most frequently detected types in GEMS.

|  | **Total<br>(N=2277)** |  | **Cases<br>(N=1113)** |  | **Controls<br>(N=1164)** |  |
| **Species** | **N** | **%** | **N** | **%** | **N** | **%** |
|---|---|---|---|---|---|---|
| A | 338 | 14.8 | 164 | 14.7 | 174 | 14.9 |
| B | 225 | 9.9 | 117 | 10.5 | 108 | 9.3 |
| C | 571 | 25.1 | 255 | 22.9 | 316 | 27.1 |
| D | 686 | 30.1 | 300 | 27.0 | 386 | 33.2 |
| E | 9 | 0.4 | 5 | 0.4 | 4 | 0.3 |
| F | 448 | 19.7 | 272 | 24.4 | 176 | 15.1 |
| **Type (species)** |  |  |  |  |  |  |
| 41 (F) | 244 | 10.7 | 152 | 13.7 | 92 | 7.9 |
| 40 (F) | 204 | 9.0 | 120 | 10.8 | 84 | 7.2 |
| 2 (C) | 178 | 7.8 | 78 | 7.0 | 100 | 8.6 |
| 1 (C) | 174 | 7.6 | 83 | 7.5 | 91 | 7.8 |
| 12 (A) | 109 | 4.8 | 59 | 5.3 | 50 | 4.3 |
| 108 (C) | 96 | 4.2 | 34 | 3.1 | 62 | 5.3 |
| 31 (A) | 83 | 3.6 | 35 | 3.1 | 48 | 4.1 |
| 18 (A) | 80 | 3.5 | 40 | 3.6 | 40 | 3.4 |
| 61 (A) | 66 | 2.9 | 30 | 2.7 | 36 | 3.1 |
| 16 (B) | 59 | 2.6 | 26 | 2.3 | 33 | 2.8 |

Total N and percentages represent the total numbers and proportions of all detected infections, including co-infections, in each group.

To validate the adenovirus type assignments from our sequencing approach, we replotted all selected specimens according to the GEMS pan-adenovirus Ct and HAdv-F40/F41 results, labeling each sample according to the species assignment of the primary infecting type (**Figure 4A**). The species assignments showed excellent correlation with the expected distribution, except for a higher proportion of untyped specimens falling within the diagonal band expected to be HAdv-F40 or F41 infections (i.e. samples positive by TAC for both pan-adenovirus and HAdv-F40/F41 targets at similar Ct values), particularly at higher Ct values. Specimens that appeared to be HAdv-F40/F41 infections by TAC, which we categorized as positive for HAdv-F40/F41 at ≤3 Ct values greater than the concomitant pan-adenovirus result (i.e. pan-adenovirus quantity primarily explained by HAdv-F40/F41 quantity), had a far lower rate of successful sequencing, with only 484 (65.5%) of 739 evaluable specimens meeting these criteria yielding a sequence result. This compared to 1405 (94.5%) of the remaining 1487 evaluable specimens expected to be primarily non-enteric. Next, we estimated virus quantity for all specimens in which HAdv-F40 or F41 was detected by ONT by scaling the TAC pan-adenovirus Ct value by the proportion of usable sequence reads aligning to HAdv-F40 or F41 (**Figure 4B**). From this, we see excellent correlation between HAdv-F40 and F41 quantity as estimated by ONT and as estimated by HAdv-F40/F41 TAC, again other than specimens expected to be HAdv-F40 or F41 but that were untyped by ONT. Finally, we re-tested a small subset of specimens by performing new PCR amplifications beginning from the original TNA to verify type assignments by Sanger sequencing, and by repeating ONT sequencing on another subset of samples. In both validations, excellent concordance was noted at both the species level, with the one exception of slightly decreased concordance at the type level that was almost exclusively due to occasional mistyping within species D (Supplementary Materials). Finally, we confirmed that PCR amplification of the G52 hexon gene using the Ad1/Ad2 primer set amplified a DNA fragment of the expected size that was sequenced-confirmed by ONT as G52 (data not shown), confirming that non-detection of G52 was due to absence of G52 infections in the study cohort, and not an artifact of our laboratory approach. Together, these results provide strong internal validation of the accuracy of the ONT sequencing results.

**Figure 4.**
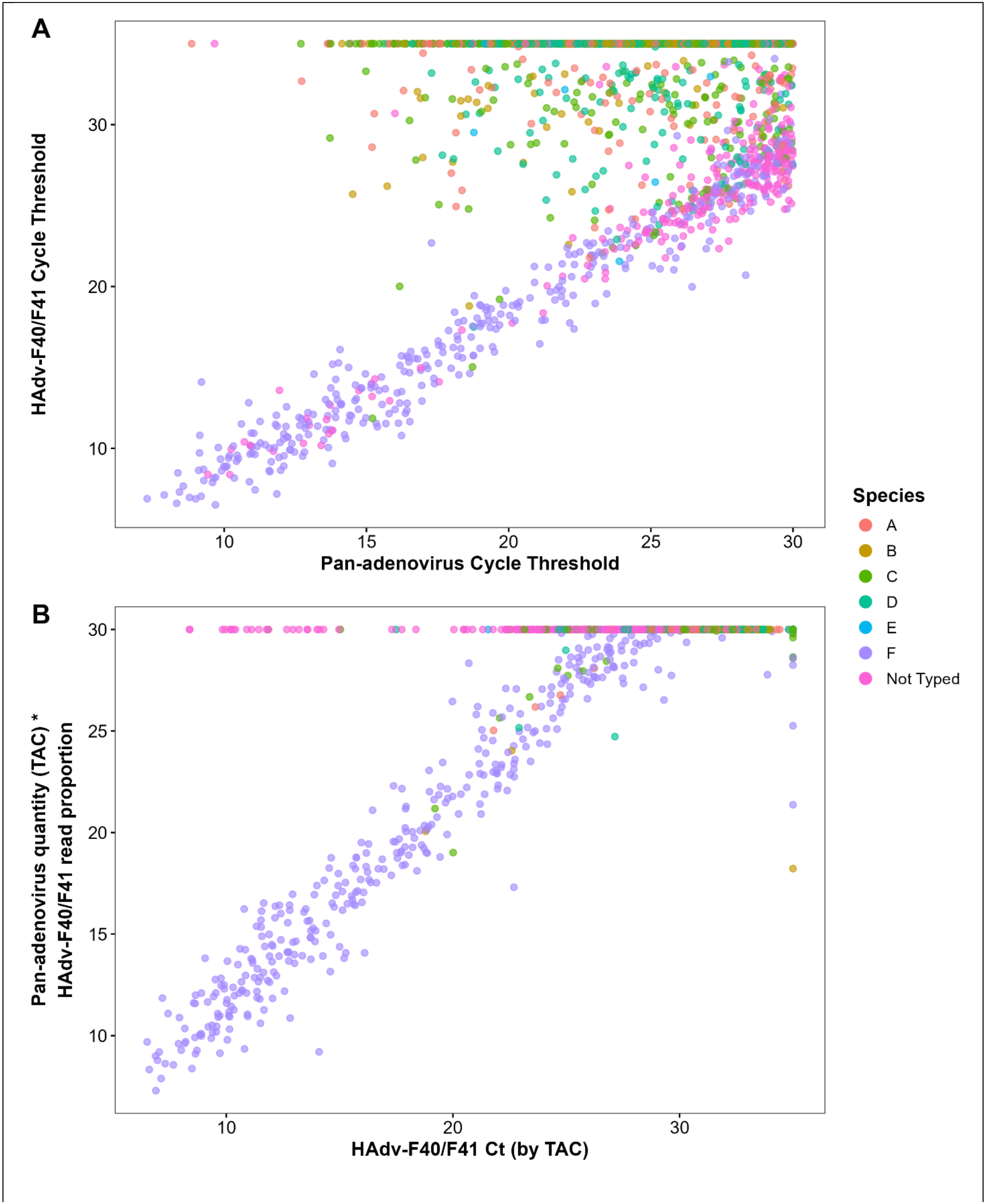
Correlations between adenovirus species assignments by ONT vs original TAC assay. A) Species assignment, denoted by color, showed the expected distribution predicted by TAC assay, with samples assigned as species F positive for both HAdv-F40/F41 and pan-adenovirus targets by TAC at similar Ct values (diagonal band), with all non-enteric samples clustered at higher or negative HAdv-F40/41 Ct values. B) HAdv-F40/F41 virus quantity, as estimated by ONT, had strong correlation with quantity as estimated by TAC.

### Adenovirus species- and type-specific associations with diarrhea and attributable fractions

For calculation of simple odds ratios, adenovirus-positive samples selected for typing but which failed to yield an assigned type were excluded from analysis, yielding a total evaluable sample size of N=5,066 cases and N=5,104 controls. The distribution of successfully typed specimens according to case or control status was generally similar to the overall distributions at each site (Supplementary Materials). When evaluating species-specific infections in cases compared to controls, only species F was detected in a significantly greater proportion of cases than controls (OR 1.589, 95% CI: 1.304-1.940, p<0.0001); species C and D were detected in a significantly greater proportion of controls than cases (**Table 4**). When evaluating type-specific infections in cases compared to controls, only a small number of types were identified in a higher proportion of diarrhea cases than healthy controls. When limiting to types that were detected at a prevalence threshold of at least 1% of all confirmed adenovirus infections, only eight types were detected in a higher proportion of cases than controls: F41, F40, A12, A18, B66, C6, B114, and B68; of these, only F41 was associated with significantly increased odds of diarrhea (OR 1.685, 95% CI: 1.288-2.214, P=0.008; **Table 4**). All other types were detected in equal or greater frequency in healthy controls compared to diarrhea cases. Similar results were seen when analysis was limited to the primary infecting type for specimens with co-infections (Supplementary Materials).

**Table 4.** Adenovirus species- and type-specific detection in diarrhea cases compared to healthy controls.

|  | **Total (N=10,170)<sup>1</sup>** |  | **Cases (N=5,066)<sup>1</sup>** |  | **Controls (N=5104)<sup>1</sup>** |  | **OR** | **95% CI** | **p-value** | **Adjusted p-value<sup>2</sup>** |
| **Species** | **N** | **%** | **N** | **%** | **N** | **%** |  |  |  |  |
|---|---|---|---|---|---|---|---|---|---|---|
| A | 338 | 3.3% | 164 | 3.2% | 174 | 3.4% | 0.948 | 0.758-1.185 | 0.7 | 0.75 |
| B | 225 | 2.2% | 117 | 2.3% | 108 | 2.1% | 1.094 | 0.832-1.438 | 0.5 | 0.75 |
| C | 571 | 5.6% | 255 | 5.0% | 316 | 6.2% | 0.803 | 0.675-0.955 | 0.012 | **0.025** |
| D | 686 | 6.7% | 300 | 5.9% | 386 | 7.6% | 0.769 | 0.656-0.902 | 0.001 | **0.003** |
| E | 9 | 0.1% | 5 | 0.1% | 4 | 0.1% | 1.260 | 0.271-6.352 | 0.8 | 0.75 |
| F | 448 | 4.4% | 272 | 5.4% | 176 | 3.4% | 1.589 | 1.304-1.940 | <0.0001 | **<0.0001** |
| **Type (species)** |  |  |  |  |  |  |  |  |  |  |
| 41 (F) | 244 | 2.4% | 152 | 3.0% | 92 | 1.8% | 1.685 | 1.288-2.214 | 0.0001 | **0.008** |
| 40 (F) | 204 | 2.0% | 120 | 2.4% | 84 | 1.6% | 1.450 | 1.085-1.945 | 0.011 | 0.32 |
| 12 (A) | 109 | 1.1% | 59 | 1.2% | 50 | 1.0% | 1.191 | 0.802-1.776 | 0.4 | 1 |
| 18 (A) | 80 | 0.8% | 40 | 0.8% | 40 | 0.8% | 1.008 | 0.632-1.605 | 1 | 1 |
| 66 (B) | 58 | 0.6% | 36 | 0.7% | 22 | 0.4% | 1.653 | 0.945-2.955 | 0.066 | 0.8 |
| 6 (C) | 47 | 0.5% | 27 | 0.5% | 20 | 0.4% | 1.362 | 0.735-2.565 | 0.31 | 1 |
| 114 (B) | 29 | 0.3% | 15 | 0.3% | 14 | 0.3% | 1.080 | 0.485-2.417 | 0.9 | 1 |
| 68 (B) | 27 | 0.3% | 15 | 0.3% | 12 | 0.2% | 1.260 | 0.550-2.951 | 0.6 | 1 |

CI: confidence interval. OR: odds ratio for case vs control status
1. Sample sizes for these calculations include all children with pan-adenovirus Ct<30 with successful type assignment plus all children with pan-adenovirus Ct ≥ 30, here considered adenovirus-negative; children with pan-adenovirus Ct<30 but without successful type assignment or without adequate specimen for typing were excluded.
2. Adjusted p-value following Benjamini-Hochberg procedure for multiple comparisons.

Next, we determined whether species- and type-specific adenovirus quantity was associated with diarrhea, using the same analytical approach employed in GEMS.^2^ For this modeling analysis, the subset of case-control pairs with complete evaluable TAC data and an adenovirus typing result was used, constituting 5214 cases and 5214 controls. At the species level, only species F showed a significant relationship between pathogen-specific attributable fraction and pathogen quantity (**Figure 5**, top row). Species B also showed a clear direct relationship between pathogen-specific attributable fraction with pathogen quantity, although the confidence intervals around the estimate were broad due to the much lower prevalence of species B infections. Untyped specimens showed a similar pattern to species F (Supplementary materials). As noted above, most untyped specimens appeared likely to be species F infections based on the TAC results, meaning that species F detection was significantly underestimated using our approach.

**Figure 5.**
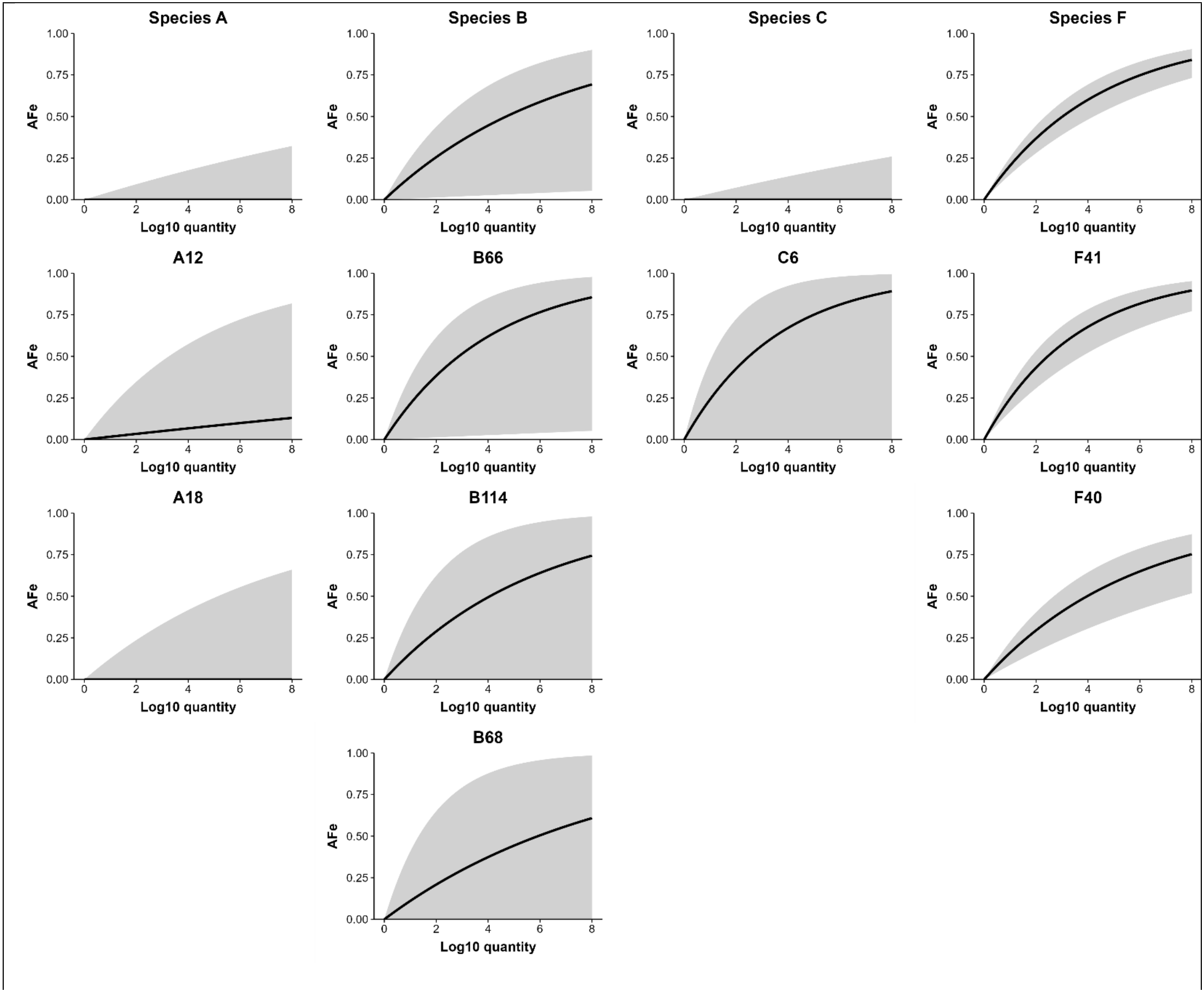
Pathogen-specific attributable fractions of each adenovirus species (top row) and types (presented vertically under the corresponding species) as a function of pathogen quantity. Only types with OR for diarrhea >1 are shown. Species D not shown as no D types had OR>1. Species E not shown due to low prevalence of species E detection (0.1% of all infections).

At the type level, only types F41 and F40 showed a significant relationship between pathogen-specific attributable fraction and pathogen quantity (**Figure 5**). Type B66 had a clear direct relationship between attributable fraction and pathogen quantity, but the confidence intervals around these estimates were wide due to lower prevalence, similar to species B in general.

The overall attributable fractions for diarrhea were 1.4% (95% CI 1.1, 1.7) for F41, 1.0 (0.6, 1.2) for F40, and 0.3 (0.0, 0.4) for B66. The sum of the attributable fraction for all non-enteric adenoviruses combined was less than one percent (0.9%; 95% CI 0.8, 1.7), and of all diarrhea attributable to adenovirus infections in GEMS, 71.9% (95% CI: 57.1, 75.8) was attributable to types F41 and F40.

### Associations between non-enteric adenovirus infections and respiratory symptoms

Finally, we evaluated the associations between non-enteric adenovirus infections and maternal report of respiratory symptoms, adjusting for child age and study site. The quantity of species A (OR 1.20, 95% CI 1.00–1.44, p=0.050) and species B (OR 1.27, 95% CI 1.05–1.52, p=0.013) were both significantly associated with report of cough, while species B was also strongly associated with report of difficulty breathing (OR 1.54, 95% CI 1.19–1.99, p=0.0009). Among individual types, type A31 had the strongest positive association with report of cough (OR 2.10, 95% CI 1.26–3.50, p=0.0044), while type B66 had the strongest association with difficulty breathing (OR 1.74, 95% CI 1.26–2.40, p=0.0008).

## DISCUSSION

In GEMS, the largest and most comprehensive case-control study of pediatric diarrheal etiology ever conducted in LMICs, we were unable to detect any meaningful contribution of non-enteric adenoviruses to diarrheal disease burden but re-confirmed the important role of species F, enteric adenovirus types F40 and F41 as etiologic agents of pediatric acute gastroenteritis. We detected an extraordinary diversity of human adenoviruses in the stool of both diarrheal cases and healthy community controls, underscoring the ubiquity of early life adenovirus infections in children in LMICs. The strengths of this study include the case-control design, the large sample size of qPCR-positive adenovirus infections available for analysis, and the application of methods enabling quantitative assessment of diarrheal attribution. Despite this, even in a dataset containing 1889 children with sequence-confirmed adenovirus infections, we were underpowered to detect species- and type-specific effects other than for species F, types F40 and F41. This suggests that even if specific non-enteric adenovirus types might be associated with diarrhea, their low prevalence would make them a rare cause at the population level and pose limited public health burden. Therefore, future efforts at adenovirus detection in non-immunocompromised children with diarrhea should utilize sensitive molecular diagnostics, preferably qPCR, specific for HAdv-F40/F41 given the limited utility of pan-adenovirus detection. Other diagnostic methods, such as stool antigen ELISA or even viral culture, have very poor sensitivity and are unreliable for HAdv-F40/F41 detection: commercial ELISA kits may miss clinically significant strains due to antigen mismatch,^30^ while viral culture is more likely to detect respiratory, not enteric, adenoviruses due to the fastidious nature of HAdv-F40/F41 in cell culture. Similarly, adenovirus-associated diarrhea prevention, including vaccine development, should focus exclusively on HAdv-F40 and F41.

Defining the role of non-enteric adenoviruses in diarrheal etiology has remained a significant challenge for numerous reasons.^12^ First, the sheer number and diversity of non-enteric adenovirus types significantly increases the difficulty of type-specific detection in stool samples, requiring advanced molecular techniques. Second, some adenovirus types, such as C2, have been observed to exhibit very prolonged shedding in young children after primary infection, up to months, meaning stool detection could simply reflect remote prior infection unrelated to current illness.^31^ In addition, some adenovirus types are believed to persist in a latent state within the gut in intestinal lymphoid cells.^32^ Reactivation of latent virus has been reported to be a risk factor for invasive disease in severely immunocompromised patients, most notably pediatric stem cell transplant recipients,^33,34^ but this could also potentially explain detection of stool shedding in otherwise healthy individuals during concurrent illnesses. Finally, other acute adenovirus-associated illnesses, particularly respiratory illnesses, can lead to adenovirus detection in stool,^35^ perhaps due to virus dissemination, direct intestinal infection, or following ingestion of respiratory secretions and sputum. These challenges can only be overcome with well-designed studies, using appropriately selected, healthy controls, in representative populations of sufficient sample size and power. We submit that the GEMS dataset is arguably the best dataset available for such an effort and that this work is the most definitive attempt yet performed.

Therefore, it was notable to observe that in GEMS, no species other than F was detected more frequently in cases than in healthy controls, and that species C and D were actually detected in significantly higher frequency in controls. A small number of previous studies have reported several non-enteric adenovirus types significantly associated with pediatric diarrhea, findings that we were unable to recapitulate. Major limitations of many prior studies are lack of control groups and/or type-specific detection. For example, in GEMS 1a, a follow-up study to GEMS that extended the original GEMS framework for an additional 12 months to include less severe diarrhea cases, non-enteric adenovirus detection by stool ELISA was significantly associated with MSD in Mali and Bangladesh, but additional typing was not performed (and was not included here due to reliance on ELISA alone for diagnosis vs qPCR).^4^ An expansive study of diarrheal etiology in China tested for adenovirus in 80,054 diarrheal samples using the same Ad1/Ad2 pan-adenovirus primer set as used here; 2669 were positive, including 2,114 in children <5 years of age.^36^ However, adenovirus typing was not performed, and lack of a control group, while understandable given the size and scope of the study, means that the clinical relevance of any adenovirus detections was unclear. An earlier, smaller study from China that did include a control group identified type B3 as significantly associated with increased odds of diarrhea,^37^ but these findings have not been replicated. A recent study from Canada, performed in children <18 years of age, found that species C (types C1, C2, C5, and C6) was significantly associated with diarrhea.^38^ A marked difference from our study, in addition to location in a high-income country and the wider age range, was that the proportion of diarrheal cases with adenovirus infection was over twice that in the control group. In GEMS, the proportions of cases and controls with adenovirus virus infection was virtually identical, with a higher number of total adenovirus infections in controls. It seems likely that sporadic outbreaks of specific adenovirus types can occur and may be captured by chance in some studies,^39^ or secular variations in type-specific incidence may be observed across years.^8,40^ In addition, the epidemiology of human adenovirus infections likely demonstrates regional variations that may also contribute to disparate outcomes.

Collectively, these reasons may help explain significant findings only observed in certain study periods and settings. Indeed, the differences in enteric adenovirus burden noted in the Africa sites in GEMS compared to VIDA,^41^ which were performed in 2007-2011 and 2015-2018, respectively, may reflect in part year-to-year and region-to-region variations in adenovirus epidemiology. The Global Pediatric Diarrhea Surveillance network has further demonstrated significant variability in global HAdv-F40 and F41-associated diarrhea burden in more recent years, with attributable fractions ranging from 6.9% - 11.9% across sampling periods, with the greatest variability noted in the South Asia region where estimates ranged as high as 17.1% in 2017-2018 to 4.8% for 2021-2022.^42^

The preponderance of evidence, however, including these new results, strongly argues against a significant public health burden of severe diarrhea associated with non-enteric adenovirus infection in young children from LMICs. On the other hand, these results further support the important role HAdv-F40 and F41 in pediatric acute gastroenteritis, particularly in infants <12 months of age, the age group with the greatest burden of enteric adenovirus-associated diarrhea in GEMS.^2^ Despite year-to-year volatility in burden estimates, studies in diverse settings have consistently demonstrated the importance of F40 and F41 in severe adenovirus-associated diarrhea in children, including in all previously cited studies. Globally, HAdv-F40/F41 infections have been estimated to be the fourth leading cause of diarrhea-associated hospitalizations in children^42,43^ and the third highest attributable cause of diarrhea-associated child mortality, similar in burden to cholera.^44^ In the VIDA study in Africa, clinical severity was generally comparable to rotavirus,^11^ and in Bangladesh, HAdv-F40/F41 was the second leading etiology of severe dehydrating diarrhea in hospitalized patients.^45^ This high burden of disease also extends to milder community-associated diarrhea: the Etiology, Risk Factors, and Interactions of Enteric Infections and Malnutrition and the Consequences for Child Health and Development (MAL-ED) birth cohort study also noted high burdens of community-associated diarrhea due to HAdv-F40/F41 in LMICs, although the incidence varied widely across locations.^3,46^

These results are further strengthened by the recognition that the attributable fractions of HAdv-F40 and F41 calculated here are likely significant underestimates. Similar calculations in the parent GEMS study estimated an attributable fraction for HAdv-F40/F41 of 7.6%. However, that analysis included all samples with HAdv-F40/F41 Ct<35 by TAC, while a more stringent cut-off of Ct<30 for the pan-adenovirus target was selected here, a difference of 1,254 presumed HAdv-F40/F41 infections that were excluded. Similarly, VIDA estimated the attributable fraction to be 2.7%, but also used a higher threshold to define positivity. In addition, most specimens unable to be sequence-confirmed in the current project appeared to be HAdv-F40/F41 infections, further lowering burden estimates. Most untyped specimens failed to generate an initial PCR amplicon, suggesting primer mismatches for wild-type HAdv-F40 and F41 strains as the most likely cause of the decreased sensitivity of our approach for these infections. This means that even among included specimens, our results underestimated attribution to HAdv-F40 and F41 and also explains the relatively high attributable fractions for untyped specimens, which were mainly comprised of HAdv-F40/F41 infections that failed sequence confirmation. Importantly, this also means that other studies that have utilized similar conventional PCR approaches (rather than real-time qPCR) to identify HAdv-F40 and F41 infections may also have underestimated the true impact of HAdv-F40 and F41 infections.

Another notable finding was the increased likelihood of concomitant respiratory symptoms in children with species A and B infections, with types A31 and B66 demonstrating significantly increased odds of cough or difficulty breathing. Numerous studies have reported a high frequency of respiratory symptoms in conjunction with stool detection of multiple adenovirus types.^35,47^ Detection of non-enteric adenoviruses in stool may reflect primary respiratory infections that also include diarrhea as a presenting symptom. Whether or not such infections should be viewed differently from purely gastroenteritis-associated illnesses or considered as targets for respiratory illness surveillance for epidemiologic purposes is not clear. While many non-enteric types can be detected in stool, HAdv-F40 and F41 are very infrequently detected in respiratory samples, irrespective of respiratory symptoms, demonstrating a narrow tropism for primary gastrointestinal tract infection.^35,48,49^

Several limitations should be noted. Given the number of specimens, our methods reflect our priority for a high-throughput approach. For definitive typing, whole genome sequencing or coverage of multiple complete adenovirus genes (e.g. hexon, penton, and fiber) is preferred due to potential for recombinant viruses that may be misclassified using single-gene approaches,^50^ but at significantly added expense and resource utilization, reducing scalability for large volumes of samples as was required here. Next, the QIAGEN PCR kit and ONT sequencing methods that we employed are somewhat less accurate than advanced generation ultra high-fidelity enzymes and other next-generation sequencing modalities, respectively. The enzyme kit was selected after extensive testing of numerous possibilities, and for unclear reasons it provided much more sensitive detection and amplification of a diversity of virus types, enabling typing of the greatest number of specimens. These limitations are also mitigated by the high sequencing depth that was afforded by our methods and the demonstration of accurate type-specific recovery of positive controls included in each library.

Nevertheless, some degree of mistyping is possible, particularly for different types within a given species, most notably species D, where numerous types may show highly conserved sequences within the targeted gene regions. In this analysis, we did not control for detection of other co-pathogens, as the primary goal was identification of the overall contribution of non-enteric adenovirus species and types to diarrhea burden. Similarly, other unmeasured confounders could be present that have differential impacts on the risk of diarrhea in the setting of infection with certain types (e.g. HAdv-F40/F41) but not others (e.g. non-enteric types), although biologically this seems less likely. Finally, it should be noted that these findings and recommendations are specific to childhood diarrhea and do not apply to immunocompromised patients, environmental surveillance, or other clinical and public health contexts in which broader detection may still be necessary.

In summary, these results strongly argue that non-enteric adenoviruses do not meaningfully contribute to the burden of childhood diarrhea in children from LMICs. We therefore propose that for the purposes of diarrheal surveillance and prevention, evaluation of stool samples for non-enteric adenoviruses should be avoided. Rather, diagnostic evaluation and diarrheal surveillance should exclusively target HAdv-F40 and F41 using real-time qPCR due to its high sensitivity and specificity, greater than conventional end-point PCR (as was demonstrated here), and far superior to stool antigen tests, which have very poor sensitivity for HAdv-F40 and F41.^2,3,30^ To reduce confusion, we also recommend that manuscripts that report stool adenovirus detection should clearly identify whether pan-adenovirus detection was utilized or whether findings are specific to HAdv-F40/F41, and that the use of the term “enteric adenovirus” should be limited to F40 and F41 alone. Given the diversity of early-life adenovirus infections in young children in LMICs, it is also clear that much additional work is needed to understand homotypic versus heterotypic adenovirus immunity both within and across species. This includes identification of immune correlates of protection in children in order to understand the limitations and possibilities for future adenovirus-vectored vaccines and to advance efforts at HAdv-F40/F41 vaccine development.

## Data availability

Source data and code used to generate all results presented are available at: https://doi.org/10.5281/zenodo.23845211.

All sequence data have been deposited into the Sequence Read Archive (SRA) at: https://submit.ncbi.nlm.nih.gov/subs/sra/SUB16343204/overview

https://submit.ncbi.nlm.nih.gov/subs/sra/SUB16542987/overview

https://submit.ncbi.nlm.nih.gov/subs/sra/SUB16501121/overview

## Acknowledgements

The authors would like to thank all GEMS families and participants, the GEMS investigators, and all GEMS network sites and staff. Sequencing was performed at the University of Vermont Integrative Genomics Resource Core Facility (RRID-SCR_021775) by Scott Tighe, Kirsten Tracy, and Dan Vellone. The computational resources that were critical to the outcome of this project were provided by the Vermont Advanced Computing Center (VACC) at the University of Vermont. Bioinformatics was performed with support by the University of Vermont Bioinformatics Shared Resource Core Facility (RRID: SCR_027493). Additional thanks to Don Seto, chair of the Human Adenovirus Working Group for providing the reference library for the project and content expertise. Matt Kinahan’s current affiliation is at the University of Idaho. Sharon Tennant’s current affiliation is at the United States Food and Drug Administration.

## Author contributions

B.L. and J.P.M. conceived of and designed the study. S.T. performed the specimen acquisition from the GEMS repository and specimen management. F.N. and M.K. performed the experiments in conjunction with the University of Vermont Integrative Genomics Resource Core Facility. K.E. and R.B.R. performed the bioinformatic analyses. B.L., R.B.R. and J.P.M. performed the statistical analyses. K.K. was PI of the parent study and provided ongoing input on the design and conduct of the study. B.L. wrote the initial draft of the manuscript. All authors edited the manuscript and have approved the work in its final form.

## Materials and Correspondence

Requests for materials and correspondence should be directed to B.L.

